# Estimated Impact of Multi-Cancer Detection Testing on the Medicare Budget

**DOI:** 10.64898/2026.12.15.26370575

**Authors:** Christopher J. Cadham, Garnet L. Anderson, Ziding Feng, Katherine A. Guthrie, Charles Kooperberg, Scott D. Ramsey

**Author notes:** **Corresponding Author:** Christopher J. Cadham, PhD, MPH Fred Hutchinson Cancer Center 1100 Fairview Ave Seattle, WA 98109.

## Abstract

**Importance:** The 2026 Consolidated Appropriations Act establishes Medicare coverage for FDA-approved multicancer detection (MCD) tests starting in 2029. The cost implications of this legislation are unclear.

**Objective:** Estimate the budget impact of the MCD testing for the Medicare age 65+ program.

**Setting:** US Medicare program.

**Participants:** Medicare beneficiaries 65 and older eligible for cancer screening.

**Interventions:** Annual MCD testing.

**Design:** We developed a budget impact model to estimate the payor costs associated with MCD testing compared to current standard of care (SoC) screening from 2029-2040. Current SoC screening rates for beneficiaries were based on the 2024 Behavioral Risk Factor Surveillance System data. MCD test characteristics were based on the NHS-Galleri Trial and PATHFINDER 2 study. Rates of abnormal SoC screening results and follow-up, along with costs of SoC screening and cancer case projections were sourced from the published literature. Cancer site-specific age, stage, and mortality distributions were gathered from the Surveillance, Epidemiology, and End Results Cancer Stat Facts. Total costs were estimated as the costs of initial screening (MCD and/or SoC), screening follow-up (MCD and/or SoC), and site-, stage-, and phase-of-care- (initial, continuing, or end-of-life) specific cancer treatment costs. Analyses estimated costs based on the legislated age thresholds where the eligibility upper age limit increases by one year annually.

**Main Outcome:** Annual and total incremental budget impact estimated as the difference in total costs between the MCD and no MCD screening scenarios for the period 2029-2040 an annual per-member per-month costs.

**Results:** Medicare coverage of MCD testing for beneficiaries ages 65+ from 2029-2040 will cost $60.8 billion relative to SoC screening alone. On a per-member per-month basis, MCD coverage would cost Medicare $1.01 in 2029 rising to $9.21 in 2040. Sensitivity analyses indicate test costs and uptake are the biggest drivers of budget impact.

**Conclusions:** Implementing MCD testing per the 2026 Consolidated Appropriations Act will increase Medicare spending by $60.8 billion dollars by 2040 with only minor offsets to cancer treatment costs through stage shifts.

**Key Points:** *Question:* What is the budget impact of Medicare coverage for multicancer detection (MCD) testing as required by the 2026 Consolidated Appropriations Act?

*Findings:* In this budget impact analysis of Medicare beneficiaries aged 65 years and older, MCD testing added $60.8 billion in spending from 2029 to 2040 relative to standard-of-care screening alone, equivalent to $1.01 per member per month in 2029, rising to $9.21 in 2040.

*Meaning:* MCD testing coverage will increase Medicare cancer spending, with stage shifts from early detection yielding limited treatment cost reductions.

## Introduction

Sec. 6221 of H.R.7148, the 2026 Consolidated Appropriations Act, established Medicare coverage for multi-cancer detection (MCD) tests,^1^ marking a significant change in CMS’ coverage of cancer screening tests. Using a single blood draw, MCD tests screen for multiple cancers many of which currently lack an FDA-approved screening technology.^2^ The legislation requires Medicare cover annual screening with an FDA-approved MCD test xstarting in 2029 for beneficiaries ages 50-64 with initial reimbursement equal to that of multitarget stool DNA testing.

Medicare spends over $4 billion on cancer screening and nearly $200 billion on cancer care annually.^3,4^ Given the cost of screening and expected growth in cancer care costs as the US population ages,^4,5^ the fiscal implications of MCD coverage for Medicare enrollees warrant evaluation. We estimate the costs of Medicare coverage for MCD testing beginning in 2029.

## Methods

We developed an R-based budget impact model from the Medicare payor perspective to compare annual costs of cancer screening, follow-up, and treatment under 1) SoC screening, and 2) MCD plus SoC screening scenarios from 2029-2040. Detailed methods are in Appendix 1.

### Population

The 2026 Consolidated Appropriations Act set age thresholds for MCD eligibility. Beneficiaries ages 50-64 on January 1, 2029 are eligible. The upper age limit increases by one year annually.

Given differences in healthcare utilization and cancer outcomes between beneficiaries over and under 65,^6,7^ we limit our analysis to Medicare beneficiaries age 65+.

### Screening Use

We used 2024 Behavioral Risk Factor Surveillance System (BRFSS) data to estimate the number of Medicare beneficiaries receiving breast, cervical, colorectal, and lung cancer screening under Medicare reimbursement eligibility. Prostate cancer screening rates, SoC screening abnormal results and follow-up rates were sourced from the published literature.

MCD eligibility was based on the Social Security Administration’s population projections. We assumed 40% annual MCD uptake among eligible beneficiaries and that follow-up rates would be similar to multitarget stool DNA testing.^8^

### Cancer Diagnoses and Staging

We applied annual cancer cases estimates for 14 cancer sites from Weir et al.^9^ apportioning them by age 65+ and using stage distributions from NCI Cancer Stat Facts.^10^ Included sites were those covered by SoC screening plus the prespecified NHS-Galleri evaluation set.^11^ We estimated cancer cases per year by stage as the sum of incident cases and continuing cases from prior years, minus deaths. We set continuing cases to zero in the first budget year given they have no effect on screening-related budget impact. Survival was estimated using annual exponential decay models fit to site- and stage-specific five-year survival rates.^12^

Test positivity and the positive predictive value of MCD testing were sourced from the NHS-Galleri Trial.^11^ Positive results were split into SoC screen-detectable cancers (32.4%) and non-SoC screen-detectable cancers (67.6%) as found in PATHFINDER 2.^13^ Within the SoC and non-SoC groups, we distributed MCD detected cancers across the 14 sites proportional to each site’s incidence share. Stage at diagnosis rates from NHS-Galleri were mapped to local (stage I, II), regional (III), and distant (IV).

MCD-detected cases could represent either genuine stage shifts, or disease that would have been detected at that stage without an MCD test. Local incidence increased when MCD-detected local cases exceeded the baseline local share of total incidence. Regional cases were split between these two groups in proportion to baseline regional and distant incidence shares. MCD-detected distant cases did not augment baseline distant incidence. All stage shifts in the MCD scenario were modeled within the same budget year.

### Cost Elements

Screening and diagnostic follow-up costs by tissue site were sourced from the published literature. Per H.R.7148, MCD test costs were set equal to the cost of multitarget stool DNA testing ($562). Follow-up was set to $1,000 per workup regardless of true- or false-positive status. Treatment costs were applied to the case counts described above by site, stage, and phase of care (initial, continuing, end-of-life) following Mariotto et al.’s framework, with incident, prevalent, and decedent cases incurring initial, continuing, and end-of-life phase costs, respectively.^4^ All costs were normalized to 2025 U.S. dollars using the medical care component of the Consumer Price Index.

### Analysis

We report total annual incremental budget impact and per-Medicare member per-month costs over 2029-2040. One-way sensitivity analyses assessed the effects of various model input parameters (Appendix 2).

## Results

Annual incremental budget impact is plotted in Figure 1 and detailed in Table 1. Under the legislated age threshold, we estimate the budget impact of MCD testing plus SoC screening compared to SoC screening alone is $60.8 billion from 2029-2040. In 2039, when ages 65-75 are eligible, MCD testing is expected to add $8.3 billion to Medicare spending with the $8.9 billion additional screening and follow-up costs marginally offset by $0.6 billion in reduced treatment costs. On a per-member per-month basis, MCD coverage would cost $1.01 in 2029 rising to $9.21 in 2040 (Appendix 3).

**Figure 1:**
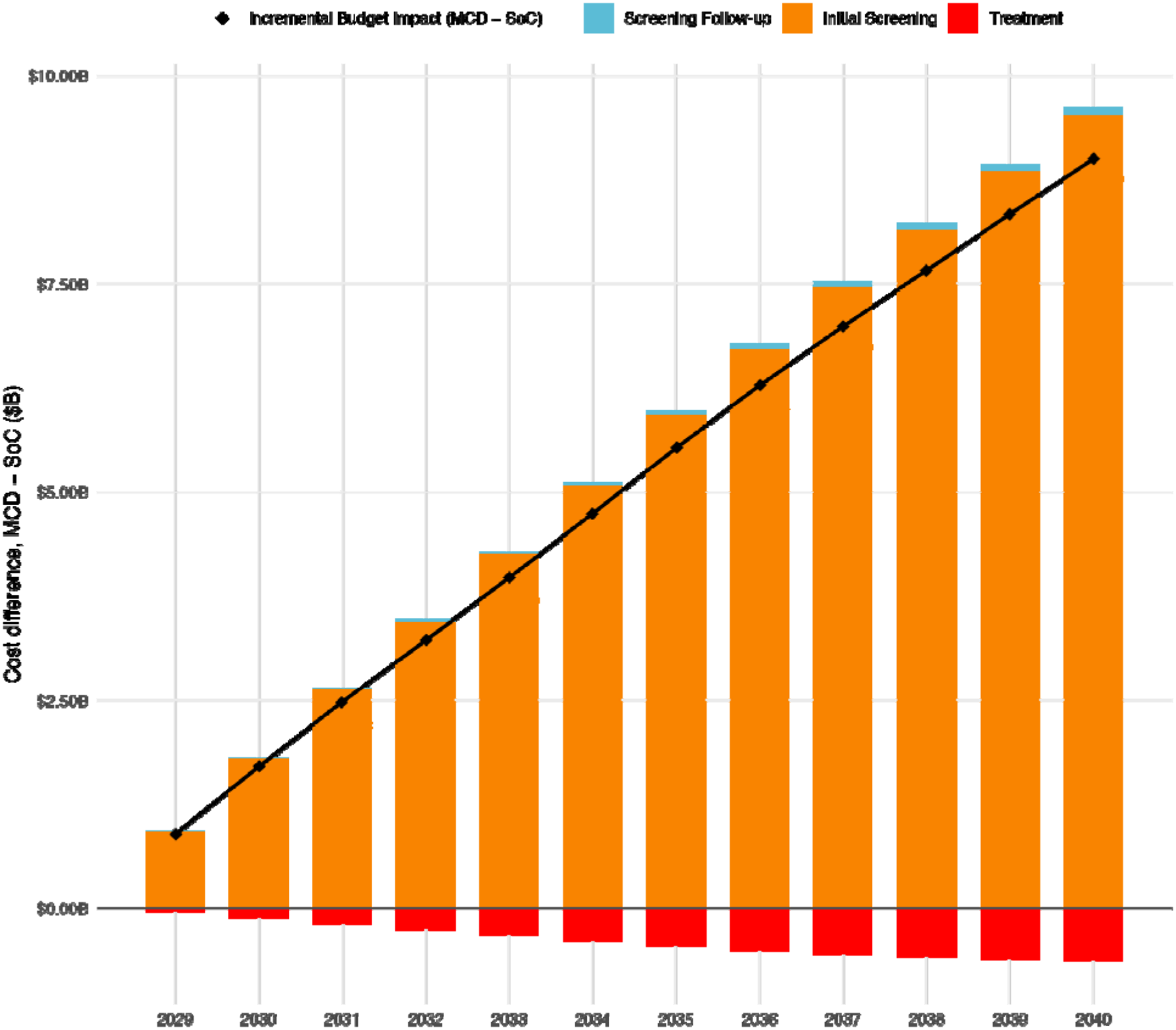
Annual Incremental Budget Impact of Multicancer Detection Testing for Medicare Ages 65+. Figure 1 Legend: Figure 1 presents differences in costs between the annual MCD Screening + SoC Screening scenario and SoC Screening Alone scenario. Stacked bars show the annual difference in spending related to initial screening tests, follow-up diagnostic testing, and cancer treatment. Positive values indicate added costs in the MCD scenario; negative values indicate reduced costs in the MCD scenario. Diamond markers indicate the incremental annual budget impact.

**Table 1:**
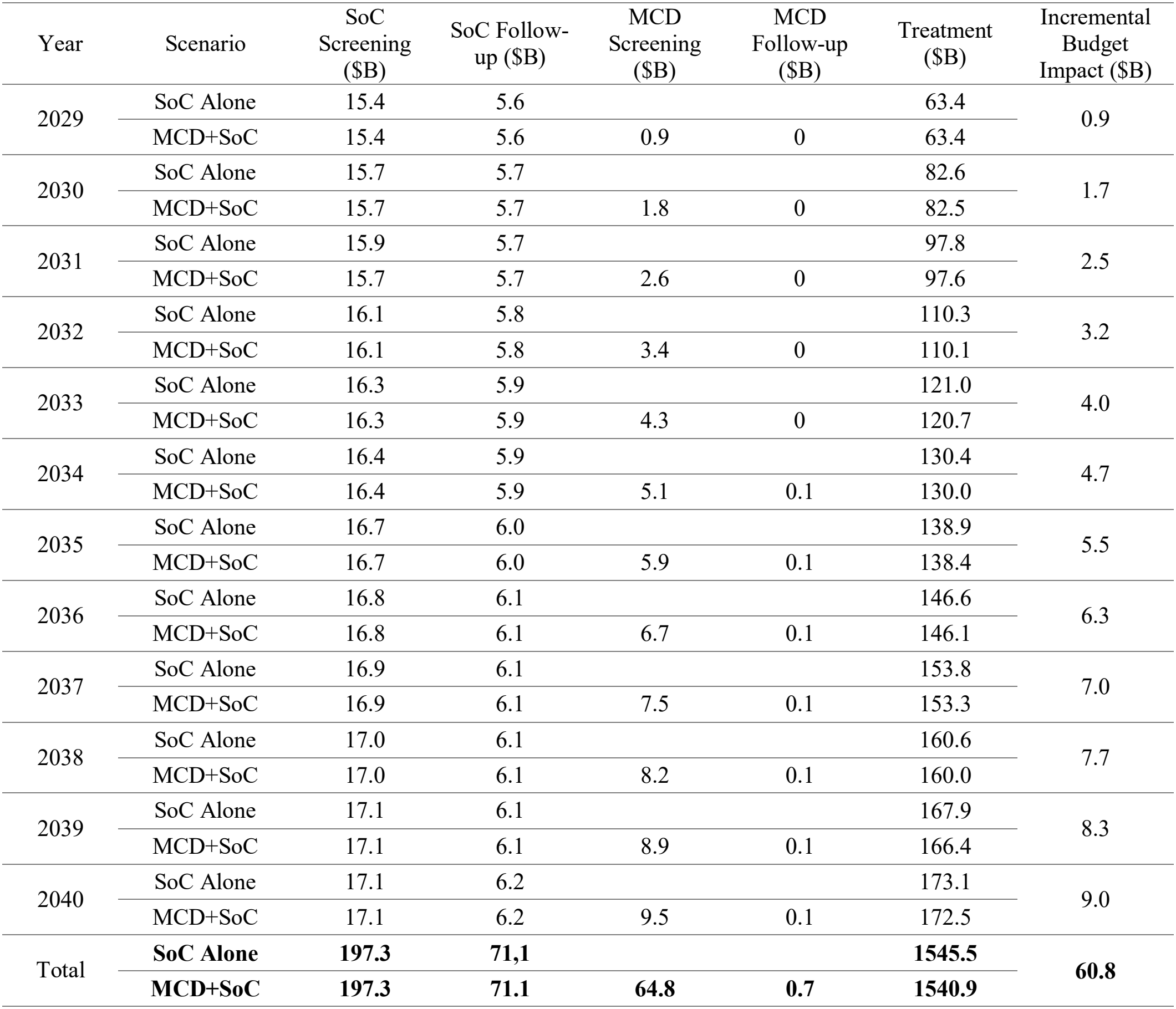
Cost Breakdown of Multicancer Detection Testing Budget Impact for Medicare Ages 65+.

Sensitivity analyses show that MCD test cost, test uptake, and changes in SoC screening use among MCD test users have the largest effects on budget impact (Figure 2 & Appendix 2).

**Figure 2:**
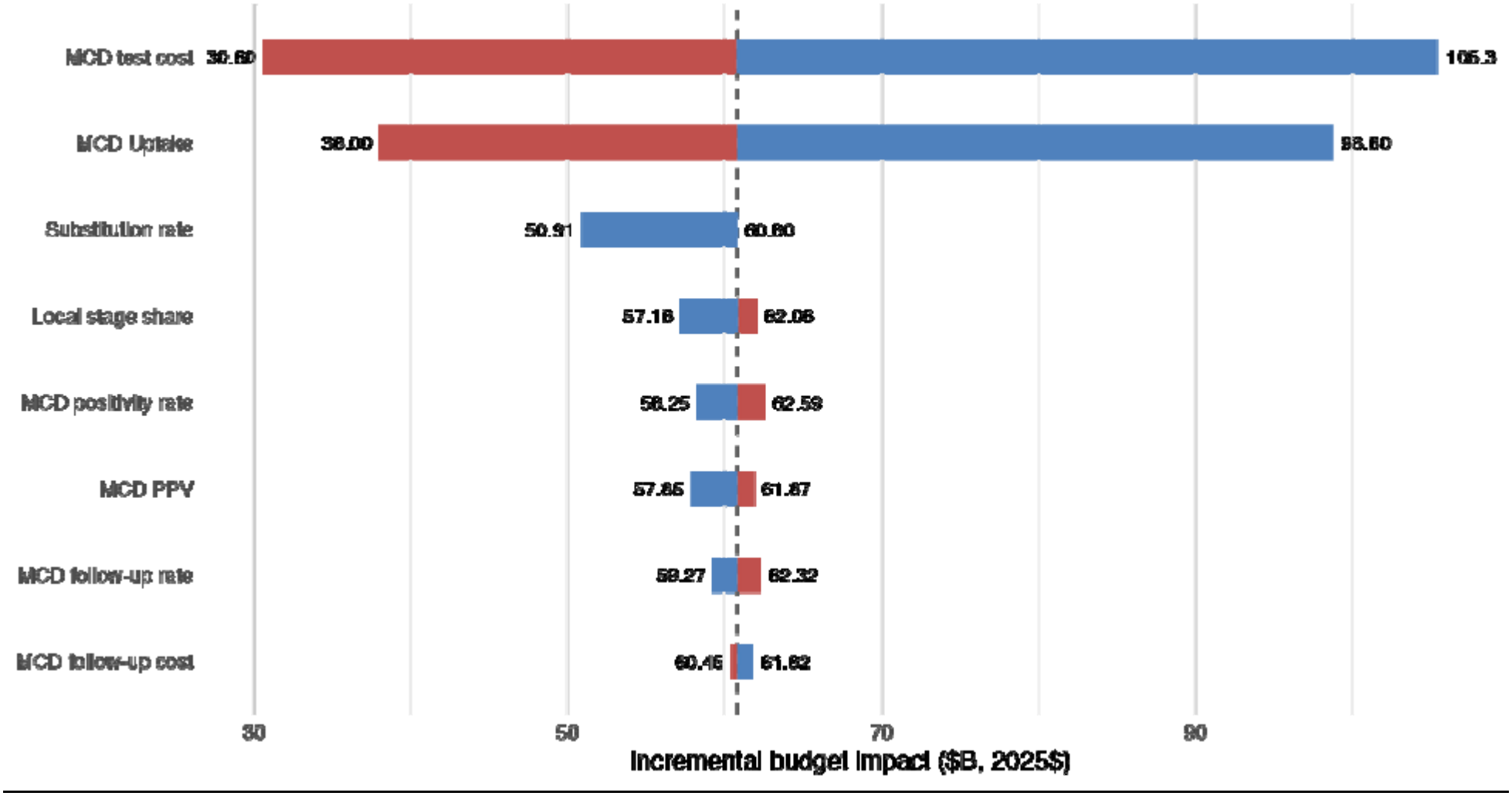
One-Way Sensitivity Analyses for Phased Coverage of MCD Testing, Medicare 65+ 2029-2040. Figure 2.1 Legend: Each pair of bars shows the incremental budget impact when one parameter is set to its low or high value, holding all other parameters at their base-case estimates. Bars are ordered by the width of their range, from largest to smallest. Red bars show the result at the parameter’s low value; blue bars show the result at the parameter’s high value. The dashed vertical line marks the base-case incremental budget impact of $60.8 billion. Labels at the end of each bar report the resulting incremental budget impact in dollars.

## Discussion

Our budget impact analysis estimates that the MCD testing provisions in the 2026 Consolidated Appropriations Act will cost Medicare $60.8 billion over 12 years starting 2029. The additional cost of MCD testing is only modestly offset by reductions in cancer treatment costs.

The results demonstrate the success of the legislation’s age restrictions at constraining costs in the early years of MCD testing, pushing major investments for expanded coverage into later years. Our estimates are substantially higher than that of the Congressional Budget Office (CBO) which projects spending on MCD testing to cost $2.3 billion between 2029 and 2035, relative to our estimates of $22.5 billion for the same period.^14^ Given limited information on how CBO estimates the program costs it is unclear what drives these differences.

Sensitivity analyses show that budget impact is driven by test cost, uptake, and potential reductions in SoC screening. Lower incremental budget impact could be seen if Medicare’s Clinical Lab Fee Schedule process results in price reductions or if competition and innovation spur manufacturers to cut prices. While MCD test manufacturers typically describe their tests as adjuncts to SoC, how patients co-use SoC and MCD screening modalities could have substantial impacts on costs. Increases in test characteristics such as test positivity, positive predictive value, and the proportion of cases detected at a local stage also reduce budget impact.

### Limitations

Our stage shift implementation assumes reductions in late stage disease occur within the budget year which provides a favorable estimation of the treatment-related cost reductions. Our stage shift implementation may also overcount early-stage disease among cancer sites with a SoC modality as MCD-detected cases may have otherwise been detected by SoC screening in the same budget year. Additionally, we assume MCD testing has the same test characteristics regardless of cancer site and we do not include all cancer sites, while individually rare these non-targetted cancers make up a large fraction of total cancer cases. As more data on MCD test characteristics and potential health benefits emerge, budget impact estimates should be updated and value assessed through cost-effectiveness.

## Conclusions

We find that implementing MCD testing per the 2026 Consolidated Appropriations Act will cost Medicare $60.8 billion during the ramp up phase with limited reductions to cancer treatment costs.

## Data Availability

All data produced in the present work are contained in the manuscript and Appendix.

## Acknowledgements

Generative AI tools were used throughout this project always under human oversight. Alphabet’s Google Scholar Labs and Anthropic’s Claude were used to identify model input parameters. All input parameters were independently verified against original sources. Claude was used to build and expand upon an initial, human-developed, version of the model, and formulas were independently validated. Claude was used to draft the Supplemental Methods Appendix, editing the main manuscript, and developing figures. Over the course of the project, various versions of Claude Sonnet and Opus were used as they were released, all above version 4.5. AI tools were not used to generate data, make independent methodological decisions, or interpret the results. The authors verified all outputs and take full responsibility for the content.

