## Supplementary Materials for "Estimated Impact of Multi-Cancer Detection Testing on the Medicare Budget"

### Appendix 1: Supplemental Methods for Budget Impact Model

### 1.1. Model Overview

#### 1.1.1 Objective

We developed a deterministic budget impact model from the perspective of the Medicare program to estimate the annual cost consequences of introducing an MCD test alongside current standard-of-care (SoC) cancer screening between 2029 and 2040. The model estimated the costs associated with cancer screening use, follow-up, and subsequent treatment under (1) a SoC screening only scenario and (2) an MCD plus SoC screening scenario. We computed the incremental budget impact as the difference in costs between the two scenarios.

#### 1.1.2 Model framework

The model operates over a 12-year time horizon (budget 2029–2040) with annual cycles. All costs are expressed in 2025 U.S. dollars; historical costs are inflated using the Bureau of Labor Statistics Consumer Price Index for medical care.

We include costs related to 14 cancer sites that represent those covered by SoC screening plus the prespecified Galleri MCD evaluation set.^1^ The included cancer sites were: bladder, breast, cervical, colorectal, esophageal, head & neck, liver, lung, lymphoma, myeloma, ovarian, pancreatic, prostate, and stomach. We excluded anal cancer despite it being among the NHS-Galleri evaluation set, due to limited data on treatment costs of anal cancer and its lower incidence.

We estimate total program cost in year *t* as:

*Total cost(t) = SoC screening cost(t) + MCD screening cost(t) + Cancer treatment cost(t)*

We computed total costs separately under the SoC-only base case and MCD scenarios. Incremental budget impact is the difference between total cost in the MCD scenario and total cost base case scenario.

#### 1.1.3 Populations modeled

The model is parameterized for Medicare beneficiaries aged 65 years and older. Beneficiary counts are drawn from the Social Security Administration’s 2026 Trustees Report intermediate population projections to reflect the change in demographics across the projection period. Based on Medicare enrollment from 2021-2025, we assumed 98.4% of individuals over the age of 65 would be enrolled in Medicare. We did not separate enrollment by type of Medicare (traditional or advantage) as BRFSS does not include questions on Medicare Advantage.

While MCDs will largely be available to Medicare beneficiaries who are under 65 (those eligible through disability or end-stage renal disease), we did not include these individuals in the budget impact model as their healthcare resource utilization costs and cancer-related outcomes differ from beneficiaries over the age of 65.^2,3^

#### 1.1.4 Scenarios

We estimate costs for two screening scenarios with incremental budget impact being the difference between the two:

- Base Case SoC Screening Only - Standard-of-care screening only; no MCD utilization.
- MCD+SoC Screening Scenario : MCD coverage phased in by age over 12 years (2029-2040) following the adoption schedule described in the 2026 Consolidated Appropriations Act.^4^

1.1.5 Use of Generative AI

Generative AI tools were used throughout this project always under human oversight. Alphabet’s Google Scholar Labs and Anthropic’s Claude were used to identify model input parameters. All input parameters were independently verified against original sources. Claude was used to build and expand upon an initial, human-developed, version of the model, and formulas were independently validated. Claude was used to draft the Supplemental Methods Appendix, editing the main manuscript, and developing figures. Over the course of the project, various versions of Claude Sonnet and Opus were used as they were released, all above version 4.5. AI tools were not used to generate data, make independent methodological decisions, or interpret the results. The authors verified all outputs and take full responsibility for the content.

### 1.2. Inputs and Data Sources

Model input parameters are summarized in Table 1.1.

Table 1.1: Model Input Parameters

| **Input** | **Base Case Value** | **References** |
| --- | --- | --- |
| *Standard of Care Screening Scenario* | | |
| **Screening Modality Use, annual probability (%)** | | |
| Mammography | 31.2 | Estimated from BRFSS (see below) |
| Cervical cancer screening | 4.6 |  |
| Lung cancer screening | 2.4 |  |
| Colonoscopy | 12.3 |  |
| CT colonography | 0.6 |  |
| Sigmoidoscopy | 1.4 |  |
| FIT | 7.3 |  |
| Cologuard | 2.5 |  |
| Prostate cancer screening | 17.9 | Kim et al., 2022^5^ |
| **Proportion screened requiring work-up (%)** | | |
| Mammography | 11.6 | Lehman et al., 2016^6^ |
| Cervical cancer screening | 3.06 | Feldman et al., 2022^7^ |
| Lung cancer screening | 17.3 | Silvestri et al., 2023^8^ |
| Prostate cancer screening | 8.4 | Espaldon et al., 2014^9^ |
| CT Colonography | 16.7 | Johnson et al., 2008^10^ |
| Sigmoidoscopy | 23.2 | Weissfeld et al., 2011^11^ |
| FIT | 7.6 | Selby et al., 2018^12^ |
| Cologuard | 14.1 | Eckman et al., 2020^13^ |
| **Proportion that complete work-up** | | |
| Mammography | 87.8 | Lawson et al., 2022^14^ |
| Cervical cancer screening | 75.3 | Feldman et al., 2022^7^ |
| Lung cancer screening | 82.3 | Rivera et al., 2022^15^ |
| Prostate cancer screening | 50.3 | Qian et al., 2024^16^ |
| CT Colonography | 75.0 | Assumption |
| Sigmoidoscopy | 78.7 | Weissfeld et al., 2011^11^ |
| FIT | 48.7 | Mohl et al., 2023^17^ |
| Cologuard | 66.6 | Mohl et al., 2023^17^ |
| **Screening Modality Primary Screen Cost ($, 2025)** | | |
| Mammography | 148 | Halpern et al., 2024^18^ |
| Cervical cancer screening | 39 |  |
| Lung cancer screening | 197 |  |
| Prostate cancer screening | 20 |  |
| Colonoscopy | 1034 |  |
| CT colonography | 870 |  |
| Sigmoidoscopy | 484 |  |
| FIT | 18 |  |
| Cologuard | 562 |  |
| **Screening Modality Follow-Up Cost ($, 2025)** | | |
| Mammography | 1268 | Ong & Mandl, 2015^19^ |
| Cervical cancer screening | 166 | CMS reimbursement for Colposcopy w/biopsy |
| Lung cancer screening | 6351 | Lokhandwala, et al., 2017^20^ |
| Prostate cancer screening | 706 | Yun et al., 2023^21^ |
| Colorectal cancer screening | 1034 | Halpern et al., 2024^18^ |
| *Multi-Cancer Detection Scenario* | | |
| **Screening Modality Use** | Same as SoC scenario |  |
| **Other MCD Inputs** | | |
| MCD testing rate (%) | 40.0 | Assumption |
| MCD test positivity rate (%) | 0.9 | NHS-Galleri Trial^22^ |
| MCD test positive predictive value (%) | 52.0 | NHS-Galleri Trial^22^ |
| MCD test follow-up (%) | 65.0 | Assumption |
| MCD test cost ($) | 562 | Based on the price of Cologuard^4^ |
| MCD test follow-up cost ($) | 1000 | Assumption |

#### 1.2.1 Cancer screening use and costs

##### 1.2.1.1 Standard-of-care cancer screening

SoC screening use was estimated using 2024 BRFSS data. We identified individuals with Medicare insurance who were eligible for SoC screening based on Medicare reimbursement rules, regardless of guideline recommendations. We estimated the proportion of all Medicare enrollees who used each screening modality in the past 12 months based on self-reported use of screening for breast, cervical, colorectal, and lung cancers.

Screening modalities were: mammography for breast cancer screening; cytopathology and/or human papillomavirus testing for cervical cancer screening; colonoscopy, flexible sigmoidoscopy, computed tomography (CT) colonography, fecal immunochemical testing (FIT), and multitarget stool DNA testing (Cologuard, Exact Sciences Corporation) for colorectal cancer screening; and low-dose CT for lung cancer screening.

For colorectal cancer screening, we adopted a tiered approach where a colonoscopy in the past 12 months was counted as a screening colonoscopy if the respondent reported no other colorectal cancer screening test in that period. A flexible sigmoidoscopy was counted as a screening test if the respondent reported no other screening test, with the exception of a colonoscopy, in the past 12 months. CT colonography was classified as a screening test if a stool-based test was not used in the past 12 months. We allowed for the use of multiple types of stool-based tests in a single year.

Because the prostate cancer screening module appeared in only 9 states and territories in the 2024 fielding of BRFSS, we use estimates on the rate of prostate-specific antigen (PSA) testing from Medicare Advantage enrollees age 70+ from Kim et al.^5^ Based on this rate, we estimate the proportion of all Medicare enrollees who completed PSA screening using BRFSS estimates of the number of eligible enrollees and number of all enrollees consistent with how we estimated use of other screening modalities.

Costs for initial SoC screening were sourced from Halpern et al.^18^

##### 1.2.1.2 Multi-cancer detection testing

Table 1.2: Number of Medicare Beneficiaries 65+ Eligible for MCD Testing 2029-2040

| **Year** | **Upper age on Jan 1** | **MCD eligible (n)** |
| --- | --- | --- |
| 2029 | <65 | 4,106,562 |
| 2030 | <66 | 7,985,948 |
| 2031 | <67 | 11,694,929 |
| 2032 | <68 | 15,311,185 |
| 2033 | <69 | 18,924,193 |
| 2034 | <70 | 22,578,482 |
| 2035 | <71 | 26,352,909 |
| 2036 | <72 | 29,893,647 |
| 2037 | <73 | 33,191,775 |
| 2038 | <74 | 36,290,681 |
| 2039 | <75 | 39,376,426 |
| 2040 | <76 | 42,390,744 |

MCD screening eligibility was set based on the age thresholds from Section 6221 of the Consolidated Appropriations Act (Table 1.2).^4^ In 2029, 4.1 million individuals are 64 on January 1^st^ and will turn 65 and subsequently be eligible for MCD screening in the model’s 2029 budget year. In each successive year the eligible cohort expands because the Section 6221 age threshold increases by one year of age. The SSA population estimates account for projected population growth, therefore estimates account for changes in eligibility and demographics over the budget period. In the MCD plus SoC arm, we assumed that 40% of MCD-eligible individuals would receive an MCD test in any given year, and that MCD use would not displace SoC screening in the base case.

The MCD payment provisions of the 2026 Consolidated Appropriations Act set reimbursement for MCD testing equal to that for multitarget stool DNA testing for tests furnished prior to 2031.^4^ For tests conducted in 2031 and later, reimbursement will be set using a Clinical Laboratory Fee Schedule (CLFS)-based price, with the multi-target stool DNA testing rate serving as a ceiling that MCD reimbursement cannot exceed. In the absence of an established CLFS rate for MCD tests, we assumed the cost of MCD testing is equal to the cost of multitarget stool DNA testing across all budget years.

#### 1.2.2 Cancer screening follow-up rates and costs

The proportion of screens requiring follow-up and the proportion of individuals who complete follow-up were sourced from the published literature for each screening modality (Appendix Table 1.1).

For colorectal screening, colonoscopy has no follow-up procedure while follow-up procedures for all other modalities are colonoscopy.

For the remaining cancer sites, we sourced follow-up procedures and costs from the published literature (see Appendix Table 1.1).

We assumed that follow-up rates for MCD testing would be similar to follow-up for multitarget stool DNA testing (65%). MCD test follow-up was assumed to cost $1,000 per test and not vary by whether the result was a true positive or false positive.

#### 1.2.3 Cancer incidence and stage distribution

National incident case counts for the 14 cancer sites of interest were obtained from Weir et al.^23^ and were linearly interpolated between their 2015 and 2050 projections to produce calendar-year–specific counts for each budget year. Stage-at-diagnosis distributions and the proportion of cases among those age 65+ were obtained from the National Cancer Institute Surveillance, Epidemiology, and End Results (SEER) program Cancer Stat Facts and applied to the Weir estimates to determine stage-specific incidence among individuals 65+.^24^ Sites with non-trivial proportions of unstaged cases had unstaged volumes redistributed proportionally across local, regional, and distant stages. Consistent with the interpolated Weir et al. projections, modeled cancer incidence varies by calendar year over the budget period.

#### 1.2.4 Survival

Five-year relative survival by cancer site and stage at diagnosis was obtained from NCI Cancer Stat Facts.^24^ Annual survival was derived assuming an exponential decay over the five-year window:

*S_annual = exp(−λ),* where

*λ = −ln(S₅) / 5*

and *S₅* is the published five-year relative survival and *λ* is the implied annual hazard. Annual survival is used to estimate the number of living patients carried into successive years for treatment-cost modeling (see Section 3.2).

#### 1.2.5 Treatment unit costs

Average per-patient cancer treatment costs by site, stage, and phase of care (Initial, Continuing, End-of-Life) were drawn from Mariotto et al. and inflated to 2025 dollars using the CPI.^25^ Mariotto reports stage-specific costs for most cancer sites; for sites where the source provides only stage-aggregated values (lymphoma and multiple myeloma) we apply the same value across all three stages, while costs for Local and Regional prostate cancer were set at the same values.

**1.3. Computational Methods**

The model was built in R 4.5.1. Below, we outline the approach to estimate screening and treatment costs. The model uses a single year cycle length where MCD detections, stage shifts, and costs accrue annually.

#### 1.3.1 Screening costs

#### For each modality we estimated screening and follow-up costs based on the proportion of individuals who undergo screening and the proportion who follow-up following an abnormal result.

#### 1.3.2 Cancer treatment cost

Cancer treatment costs were estimated by tracking each site × stage × phase combination for the 14 included cancers and applying site-stage-phase specific costs from Mariotto et al.^25^ In each year, incident patients who will not die in that budget year will incur initial-phase costs while those who die incur end-of-life costs. In the first budget year, the number of continuing cases is set to 0 as the cost of treatment for individuals who have already been diagnosed is not impacted by MCD testing. In subsequent budget years, surviving patients incur continuing-phase costs, while a stage-specific fraction of diagnosed patients will die and incur end-of-life costs based on stage-specific survival rates.

#### *1.3.2.1 MCD-detected case counts and stage shift*

The use of MCD testing was assumed to impact the distribution of cancer stage-at-detection and not incidence. We assume that an MCD test will identify a cancer that would have otherwise been detected in that budget year either through clinical or SoC screening detection.

The total number of MCD-detected true-positive cancers in year *t* is:

*N_TP_(t)_ = N_MCD_eligible_(t)_ × r_MCD_uptake × r_MCD_pos × r_MCD_followup × MCD_PPV*

Where the MCD test positivity and positive predictive values are sourced from the NHS-Galleri Trial.

Detections are then distributed across sites and stages in three steps.

##### Step 1 — Site allocation

We allocated MCD true positives to the 14 modeled sites using the following procedure:

- 32.4% of MCD true positives were assigned to the five SoC sites (breast, cervical, colorectal, lung, prostate), distributed within that group in proportion to each site’s share of total SoC-site incidence.
- The remaining 67.6% were assigned to the 10 non-SoC sites in proportion to each site’s share of total non-SoC-site incidence.

The 32.4%/67.6% split reflects the results of PATHFINDER 2 where 67.6% of cancers detected were in sites that did not have a SoC screening modality.^26^

##### Step 2 — Stage allocation

Site-level detections are partitioned into local, regional, and distant disease based on the number of cases detected in each stage from NHS-Galleri.^22^ As NHS-Galleri reported results as Stage I-IV, we mapped Stage I and II cases to local disease, Stage III cases to regional, and Stage IV cases to distant disease, with the exception of myeloma where we group disease as local (Stage I or II) and distant (Stage III and IV).

##### Step 3 — Stage shift from MCD testing

To compute treatment costs from the resulting earlier detection of cases through positive MCD tests, MCD-detected cases were incorporated into a modified incidence pool that reflects the stage migration induced. The model recognizes that some share of detections at each stage would have presented at that stage regardless of MCD screening. The stage-shift adjustment redistributes the pool of early-stage MCD detections, those at a Local or Regional stage, sequentially across the baseline stages in proportion to each site’s baseline stage distribution with a cap at the Local stage to ensure that there are no fewer Local cases than there were absent MCD screening.

For each site, we define the baseline stage-distribution weights:

- π_L = baseline Local / (baseline Local + baseline Regional + baseline Distant)
- π_R = baseline Regional / (baseline Local + baseline Regional + baseline Distant)
- π_D = baseline Distant / (baseline Local + baseline Regional + baseline Distant)

where π_L + π_R + π_D = 1. Let the early-detection pool be *E = MCD Local detections + MCD Regional detections*. The redistribution proceeds in two sequential steps:

**Step 3a — Local.** The portion of *E* attributable to cases that would have presented at the Local stage regardless of MCD and therefore do not represent a stage shift, is capped at the number of MCD Local detections observed:

*E_no-shift,Local = min(MCD Local detections, π_L × E)*

*E_1 = E − E_no-shift,Local*

**Step 3b — Regional. And Distant** The Regional and Distant baseline weights are renormalized over the remaining pool to account for cases that, in the absence of MCD testing, would have been diagnosed at the regional stage. *R_1_* and *D_1_* represent the Regional and Distant shares following this renormalization. MCD-detected Distant cases are assumed to be cases that would have been clinically diagnosed at distant stage later in the budget year and result in no change to the incidence of distant cases.

The adjusted incidence pools are then:

- Adjusted Local incidence = baseline Local + (MCD Local detections − E_no-shift,Local)
- Adjusted Regional incidence = baseline Regional + (MCD Regional detections – R_1_)
- Adjusted Distant incidence = baseline Distant – D_1_

This stage-shift mechanism is the principal driver of treatment-cost savings under MCD scenarios. It assumes that MCD detected cases are a stage shift within the current budget year which has cost implications. This reduces the cost of treating distant disease in the current year and not in later budget years that could be outside of the time horizon which likely overestimates the treatment cost savings. This also likely underestimates the dwell time in early-stage disease for cancer sites.^27^

#### 1.3.3 Displacement of SoC screening

MCD testing is currently proposed as a supplement to SoC screening. However, some individuals who undergo MCD testing may forgo SoC screening. We include displacement of SoC screening in a one-way sensitivity analysis by assuming that a fixed proportion of MCD-tested beneficiaries, the substitution rate, reduces their use of SoC screening for the year. Due to limited data on which modalities would be most affected, we apply the reduction uniformly across all SoC modalities. Therefore, all modalities are reduced by the same fraction.

The displacement of SoC screening reduces both costs from the initial screen and follow-up. As our model does not directly link SoC screening use to cancer incidence or mortality we do not estimate any changes to cancer incidence, prevalence, mortality or treatment costs related to reductions in the use of SoC screening which will increase uncertainty in the reliability of our estimates at higher levels of substitution given potential reductions in SoC-detected cancers.

In the base case, the substitution rate is set to zero. It is only varied in the sensitivity analyses described below (Appendix 2).

### 1.4 Outcomes

The primary outcome of interest is the annual and total incremental budget impact for the 2029 to 2040 period. Budget impact is estimated as the difference in total costs between the MCD+SoC screening scenario and the SoC screening alone scenario. We also estimate budget impact per-Medicare member per month, estimating how much monthly premiums would need to be raised to account for additional costs from MCD testing each year. We also report screening and treatment costs per year for each scenario.

### 1.5 Assumptions

We summarize below some key model assumptions in the base case and in sensitivity analyses.

#### 1.5.1 Base case assumptions

##### Population

- Medicare enrollment is drawn from year-specific Social Security Administration population projections (2026 Trustees Report, Alternative 2) and therefore varies over the horizon. The eligible MCD cohort expands year-over-year both because the Section 6221 age threshold widens by one year of age annually and because the underlying population is taken from each year’s projection.

##### Cancer screening

- Eligibility for SoC screening is defined by Medicare reimbursement rules, not by clinical guideline recommendations. All BRFSS respondents meeting reimbursement criteria are assumed eligible.
- Screening rates, abnormal-result rates, and follow-up rates are constant over the time horizon.

##### MCD test

- MCD test characteristics are applicable to a U.S. Medicare screening population. Test positivity (0.9%), positive predictive value (52.0%), and stage-of-diagnosis were derived from the NHS-Galleri trial. We also assume that test characteristics do not change over time.
- MCD uptake among eligible beneficiaries is 40% in the analysis and does not change over time.
- MCD use does not displace SoC screening in the base case (substitution is examined only in sensitivity analyses).
- MCD diagnostic follow-up is completed by 65% of test-positive beneficiaries. This is equal to the follow-up rate for multitarget stool DNA testing and does not change over time.
- The distribution of MCD test true positive cases is proportional to the incidence of those cases within the categories of sites with a SoC screening modality (which make up 32.4% of positive cases) and sites without a SoC screening modality (which make up 67.6% of positive cases). The split between site with/without SoC screening comes from PATHFINDER 2. Limited data exist on site-specific test characteristics of MCD tests.
- MCD testing did not change total cancer incidence. Within a site and budget year, each MCD case at a local or regional stage is offset by a reduction in cases that would have been diagnosed that year at a regional or distant stage. Cases diagnosed at the distant stage do not impact the number of cases in the distant pool. They are assumed to be cases that would have been detected later in that budget year. This also eliminates overdiagnosis which has the potential to increase costs if MCDs detect cancer cases that would have otherwise not been detected and subsequently treated during the individual’s lifetime.

##### Costs

- MCD follow-up cost is set at $1,000 per test regardless of the type of follow-up site and does not vary by whether the result is a true positive or false positive.
- Cancer treatment costs are fixed and do not increase in later budget years.

**1.6 CHEERS 2022 Checklist**

| **Topic** | **No.** | **Item** | **Location where item is reported** |
| --- | --- | --- | --- |
| **Title** |  |  |  |
|  | 1 | Identify the study as an economic evaluation and specify the interventions being compared. | Title |
| **Abstract** |  |  |  |
|  | 2 | Provide a structured summary that highlights context, key methods, results, and alternative analyses. | Abstract |
| **Introduction** |  |  |  |
| **Background and objectives** | 3 | Give the context for the study, the study question, and its practical relevance for decision making in policy or practice. | Introduction |
| **Methods** |  |  |  |
| **Health economic analysis plan** | 4 | Indicate whether a health economic analysis plan was developed and where available. | None developed |
| **Study population** | 5 | Describe characteristics of the study population (such as age range, demographics, socioeconomic, or clinical characteristics). | Population and Screening Use |
| **Setting and location** | 6 | Provide relevant contextual information that may influence findings. | Methods; Appendix 1.1 |
| **Comparators** | 7 | Describe the interventions or strategies being compared and why chosen. | Methods; Appendix 1.1.4 |
| **Perspective** | 8 | State the perspective(s) adopted by the study and why chosen. | Methods; Appendix 1.1.1 |
| **Time horizon** | 9 | State the time horizon for the study and why appropriate. | Methods; Appendix 1.1.1 |
| **Discount rate** | 10 | Report the discount rate(s) and reason chosen. | None used |
| **Selection of outcomes** | 11 | Describe what outcomes were used as the measure(s) of benefit(s) and harm(s). | Analysis; Appendix 1.4 |
| **Measurement of outcomes** | 12 | Describe how outcomes used to capture benefit(s) and harm(s) were measured. | Analysis; Appendix 1.4 |
| **Valuation of outcomes** | 13 | Describe the population and methods used to measure and value outcomes. | No value assessment included |
| **Measurement and valuation of resources and costs** | 14 | Describe how costs were valued. | Cost Elements; Appendix 1.2.2, 1.2.5, 1.3.1, 1.3.2 |
| **Currency, price date, and conversion** | 15 | Report the dates of the estimated resource quantities and unit costs, plus the currency and year of conversion. | Cost Elements; Appendix 1.1.2 |
| **Rationale and description of model** | 16 | If modelling is used, describe in detail and why used. Report if the model is publicly available and where it can be accessed. | Methods; Appendix 1.1.2 |
| **Analytics and assumptions** | 17 | Describe any methods for analysing or statistically transforming data, any extrapolation methods, and approaches for validating any model used. | Appendix 1.5 |
| **Characterising heterogeneity** | 18 | Describe any methods used for estimating how the results of the study vary for subgroups. | Not included |
| **Characterising distributional effects** | 19 | Describe how impacts are distributed across different individuals or adjustments made to reflect priority populations. | Not included |
| **Characterising uncertainty** | 20 | Describe methods to characterise any sources of uncertainty in the analysis. | Analysis; Appendix 2 |
| **Approach to engagement with patients and others affected by the study** | 21 | Describe any approaches to engage patients or service recipients, the general public, communities, or stakeholders (such as clinicians or payers) in the design of the study. | Not applicable |
| **Results** |  |  |  |
| **Study parameters** | 22 | Report all analytic inputs (such as values, ranges, references) including uncertainty or distributional assumptions. | Appendix 1.2 |
| **Summary of main results** | 23 | Report the mean values for the main categories of costs and outcomes of interest and summarise them in the most appropriate overall measure. | Results |
| **Effect of uncertainty** | 24 | Describe how uncertainty about analytic judgments, inputs, or projections affect findings. Report the effect of choice of discount rate and time horizon, if applicable. | Results; Appendix 2 |
| **Effect of engagement with patients and others affected by the study** | 25 | Report on any difference patient/service recipient, general public, community, or stakeholder involvement made to the approach or findings of the study | Not applicable |
| **Discussion** |  |  |  |
| **Study findings, limitations, generalisability, and current knowledge** | 26 | Report key findings, limitations, ethical or equity considerations not captured, and how these could affect patients, policy, or practice. | Discussion |
| **Other relevant information** |  |  |  |
| **Source of funding** | 27 | Describe how the study was funded and any role of the funder in the identification, design, conduct, and reporting of the analysis | Funding |
| **Conflicts of interest** | 28 | Report authors conflicts of interest according to journal or International Committee of Medical Journal Editors requirements. | Conflicts of interest |

*From:* Husereau D, Drummond M, Augustovski F, et al. Consolidated Health Economic Evaluation Reporting Standards 2022 (CHEERS 2022) Explanation and Elaboration: A Report of the ISPOR CHEERS II Good Practices Task Force. Value Health 2022;25. <doi:10.1016/j.jval.2021.10.008>

**Appendix 2: Sensitivity Analyses**

We conducted one-way sensitivity analyses that estimate the budget impact that changes in individual MCD testing-related parameters have while holding all other parameters constant. Larger ranges in budget impact indicate input parameters that have a greater effect on results. The parameters as well as the upper and lower bounds tested in sensitivity analyses are presented in Appendix Table 2.1.

Appendix Table 2.1: MCD Input Parameter Ranges for Sensitivity Analysis

| **Input Parameter** | **Base Case** | **Lower Bound** | **Upper Bound** |
| --- | --- | --- | --- |
| MCD test cost | $562 | $300 | $949 |
| MCD follow-up cost | $1,000 | $500 | $2,500 |
| Substitution rate | 0.0% | 0.0% | 30.0% |
| MCD positivity rate | 0.9% | 0.5% | 1.5% |
| MCD PPV | 52.0% | 40.0% | 85.0% |
| MCD follow-up rate | 65.0% | 40.0% | 90.0% |
| Local stage share | 53.5% | 25.0% | 75.0% |
| MCD Uptake | 40.0% | 25.0% | 65.0% |

**Appendix 3: Costs Estimates Per-Medicare Member Per-Month**

Table 3.1: Cost Estimates Per-Medicare Member Per-Month

| **Year** | **Medicare Populations** | **Total Budget Impact ($, Billions)** | **Total Per Member Per Month Cost ($)** | **Per Member Per Month Screening Cost ($)** | **Per Member Per Month Treatment Cost ($)** |
| --- | --- | --- | --- | --- | --- |
| 2029 | 73,402,739 | 0.89 | 1.01 | 1.06 | -0.05 |
| 2030 | 74,594,552 | 1.70 | 1.90 | 2.03 | -0.12 |
| 2031 | 75,599,635 | 2.47 | 2.73 | 2.93 | -0.20 |
| 2032 | 76,495,219 | 3.22 | 3.51 | 3.79 | -0.28 |
| 2033 | 77,369,658 | 3.97 | 4.28 | 4.63 | -0.35 |
| 2034 | 78,268,559 | 4.74 | 5.04 | 5.46 | -0.42 |
| 2035 | 79,273,128 | 5.53 | 5.82 | 6.29 | -0.48 |
| 2036 | 80,033,370 | 6.28 | 6.54 | 7.07 | -0.53 |
| 2037 | 80,545,027 | 6.99 | 7.23 | 7.80 | -0.57 |
| 2038 | 80,857,404 | 7.66 | 7.89 | 8.50 | -0.60 |
| 2039 | 81,163,349 | 8.33 | 8.56 | 9.18 | -0.63 |
| 2040 | 81,412,272 | 9.00 | 9.21 | 9.86 | -0.64 |
